# Neurophysiological Correlates of Cognitive Enhancement Following Home-Based Prefrontal tDCS in Post-Acute Sequelae of COVID-19

**DOI:** 10.64898/2026.12.21.26371121

**Authors:** Hamdi Eryilmaz, Allyson Smith, Alexandra O’Neill, Yoonju Cho, Zeina Chemali, Asif Jamil, Joan A. Camprodon

## Abstract

**Background:** Many patients with Post-Acute Sequelae of COVID-19 (PASC) experience persistent neuropsychiatric symptoms including cognitive symptoms which can significantly limit patients’ daily activities. Transcranial direct current stimulation (tDCS) has emerged as a potential therapeutic tool in mitigating cognitive deficits in several neuropsychiatric conditions.

**Methods:** In this randomized, sham-controlled study, we assessed feasibility, tolerability, and potential efficacy of a 4-week home-based tDCS treatment to the left dorsolateral prefrontal cortex (DLPFC) in patients experiencing cognitive PASC symptoms. 35 patients were assigned to either active or sham tDCS treatment. Patients completed daily 30-minute tDCS sessions for 28 days and attended 4 in-person visits at baseline, week 1, week 4 and week 8. Assessments included cognitive testing using the NIH Toolbox Cognition Battery and electroencephalography (EEG) during performance of the Eriksen Flanker Task.

**Results:** Compliance with the home-tDCS protocol was high (>90% of the sessions completed). The adverse events associated with stimulation were expected and did not differ between the treatment groups. Compared to sham, active tDCS led to a greater improvement in cognitive flexibility at 8-week follow-up (p=0.032). A treatment-related change in P300 event-related potential (ERP) amplitudes was associated with improvement in cognitive flexibility (p=0.005, r=-0.64). Moreover, active tDCS resulted in a faster latency of the N200 ERP component (p=0.039), and a left-lateralized increase in fronto-parietal functional connectivity (p=0.045).

**Conclusion:** Our results show that tDCS has a favorable tolerability profile in PASC and suggest that prefrontal tDCS may improve executive function in this population.

## Introduction

Long COVID (also known as Post-Acute Sequelae of COVID-19 [PASC]) is a chronic condition characterized by symptoms that occur after a SARS-CoV-2 infection which persist for at least 3 months and cannot be explained by an alternative diagnosis [1]. Long COVID symptoms can be wide ranging affecting multiple organ systems [2] and can persist for years [3]. The most common symptoms include post-exertional malaise, fatigue, brain fog, dizziness, anxiety, sleep difficulties, gastrointestinal symptoms, loss of smell/taste, and chest pain [4,5]. Neurological symptoms, particularly fatigue and cognitive impairment (“brain fog”) are highly prevalent in Long COVID. Notably, a symptom-based clustering analysis of Long COVID has identified four distinct patient subgroups, two of which include brain fog as a core feature [6].

The detrimental effects of SARS-CoV-2 infection on brain structure have been demonstrated in a large-scale longitudinal UK Biobank imaging study, which reported reduction in gray matter volume several months after the acute infection in multiple brain areas including the anterior cingulate cortex, orbitofrontal cortex, parahippocampal gyrus, and insula [7]. Several potential mechanisms have been proposed related to the impact of SARS-CoV-2 infection on the central nervous system including immune dysregulation [8], vascular dysfunction [9], and microglia reactivity [10]. It has also been shown that such microstructural changes may compromise neuronal activity [11] and impair brain network function.

Cognitive deficits in PASC have been characterized in meta-analyses and large-scale community-based studies using neuropsychological tests [12,13]. These studies reported difficulties predominantly in executive function, attention, processing speed, and memory in PASC patients compared to individuals with no history of COVID-19 infection. In the community-based sample, the degree of the cognitive deficit appeared to be proportional to the severity of the acute phase infection, with the group with resolved symptoms showing the smallest effect (d=-0.2), and the hospitalized group showing the greatest deficit (d=-0.63) [12].

It is estimated that 6.4% of all US adults experience PASC symptoms, with up to 29.4% of those patients reporting activity-limiting symptoms in some regions [14]. The overall annual cost of Long COVID-related conditions is estimated to range between 140-600 billion USD in the US [15]. Given the high cost and prevalence of PASC, novel therapeutic strategies targeting cognitive deficits are urgently needed. Noninvasive neuromodulation has been proposed as a potential tool to remediate neuropsychiatric PASC symptoms [16–18]. Several studies that used transcranial direct current stimulation (tDCS) in PASC have demonstrated modest benefits in PASC-related fatigue [19] and cognitive function [20,21], as well as in depression and anxiety [21]; conversely, [22] reported no significant effect.

tDCS is a noninvasive brain stimulation technique used to modulate brain activity via weak electrical currents applied through electrodes on the scalp [23]. tDCS induces subthreshold changes in the membrane potentials of neurons, leading to changes in spike probability and timing [24]. In addition to changes in neuronal activity, previous work also showed that tDCS can modulate neuroinflammatory response [25] and vascular function [26], suggesting it may hold promise as an intervention for PASC symptoms. In the current study, we evaluated the acceptability, feasibility and therapeutic potential of a home-based tDCS intervention targeting the left dorsolateral prefrontal cortex (DLPFC) using a randomized, sham-controlled protocol in PASC patients with subjective brain fog symptoms. The patients underwent either active or sham tDCS treatment daily for 28 days and were evaluated for cognitive function and electroencephalography (EEG) at baseline, week 1, week 4 (end of treatment) and week 8 (4 weeks after the end of treatment). Our primary outcomes were cognitive control performance measured by Eriksen Flanker Task (EFT) and associated EEG event-related potentials (ERPs) N200 and P300, as potential markers of cognitive control [27–29]. We also assessed task-based functional connectivity between frontal and parietal regions estimated by a phase lag index given its role in cognitive control [30]. Additionally, we evaluated several other cognitive outcomes (cognitive flexibility, working memory, processing speed, and episodic memory) at baseline and follow-up visits using the NIH Toolbox cognitive battery [31].

## Methods

### Participants

35 participants between 18-65 years of age and diagnosed with PASC were enrolled (see Fig. 1 for a study flow chart). Participants were recruited through Mass General Brigham’s Neuropsychiatry Long COVID clinic referrals and community advertisements. Inclusion criteria included a confirmed SARS-CoV-2 infection (positive PCR test or “Long COVID” diagnosis by a referring physician) and subsequent persistent cognitive symptoms such as concentration deficits, slowed thinking, and memory difficulties. Exclusion criteria included contraindications to tDCS (e.g., epilepsy, metallic implants, and pregnancy), active substance dependence, premorbid neurological conditions including traumatic brain injuries, stroke, dementia, neurodegenerative diseases, and severe psychiatric disorders such as bipolar disorder and schizophrenia, as well as attention-deficit/hyperactivity disorder (ADHD). Participants with other premorbid conditions were included if it was determined that these conditions were not the primary cause for cognitive deficits.

**Figure 1.**
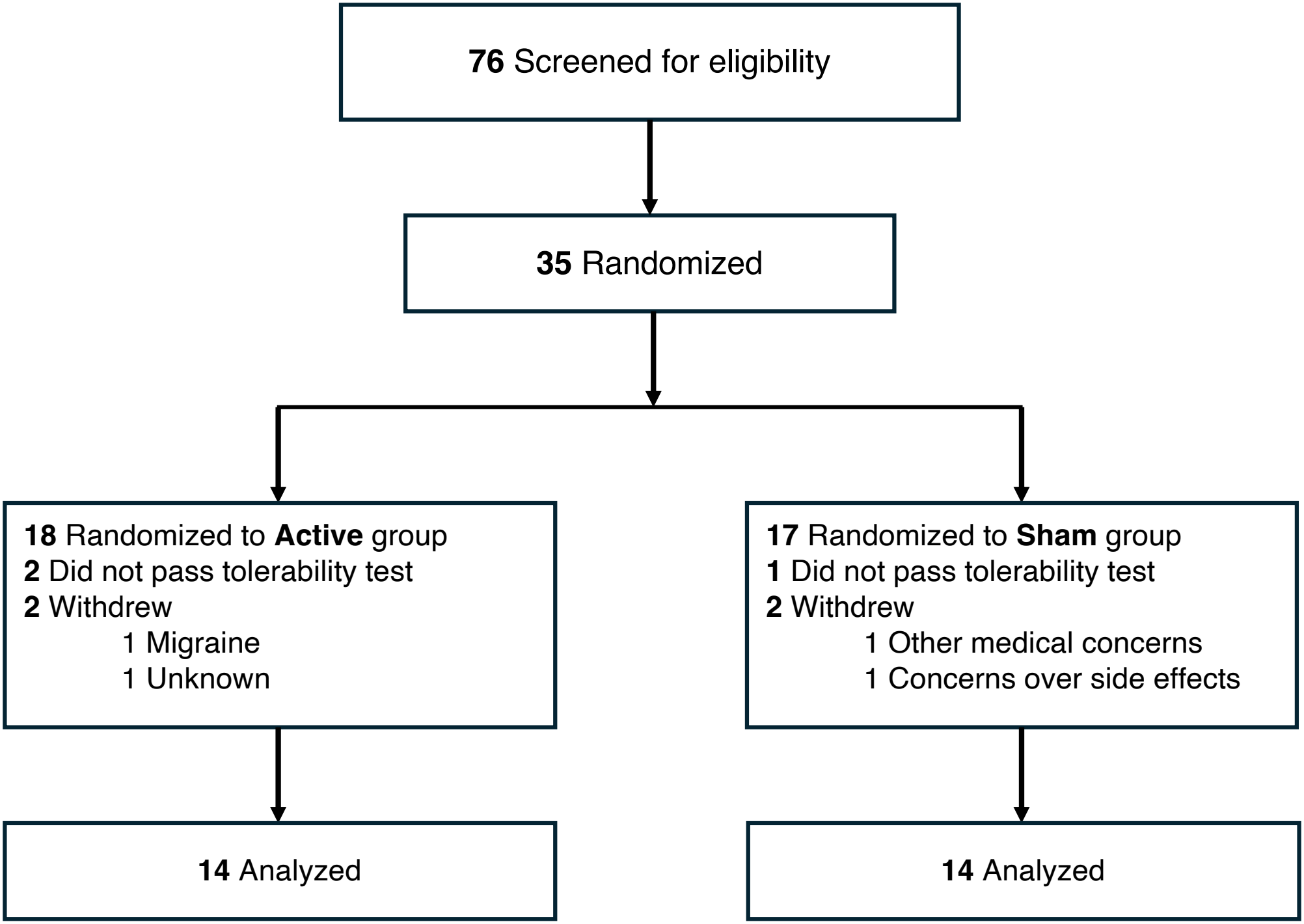
CONSORT Flow Diagram. The number of participants assessed for eligibility, allocated to treatment arms and included in the final analysis are illustrated.

### Study design and randomization

We utilized a randomized, sham-controlled design, where participants were randomly assigned to either active or sham tDCS treatment arms. The participants then underwent daily, home-based transcranial direct current stimulation (tDCS) treatment to the left DLPFC for 4 weeks. The daily stimulation sessions were self-administered by the patients and lasted 30-minutes. Participants attended 4 in-person visits across 8 weeks in which cognitive assessments were performed, and EEG data were collected during Eriksen Flanker Task (EFT) performance. These lab visits took place at baseline, week 1, week 4 (end of treatment) and week 8. Participants were randomly assigned to either active or sham tDCS groups upon enrollment. Participants and team members who performed cognitive assessments were blind to the treatment condition. tDCS devices were programmed and device training was provided by an unblinded study member not involved in analyzing data or assessing outcomes. The study was approved by the Mass General Brigham Institutional Review Board and all participants provided written informed consent. ClinicalTrials.gov registration: NCT05092516.

### Intervention

The Soterix Medical Mini-CT tDCS Device with SNAPstrap Headgear and 5x5 cm SNAPpad electrodes were used to administer tDCS (Soterix Medical Inc., Woodbridge, NJ). Stimulation was delivered at 2mA to the left DLPFC with anodal placement at F3 (left DLPFC) and cathodal placement at Fp2 (contralateral supraorbital region) based on the international 10-20 EEG system. tDCS sessions took place at home for 28 consecutive days following the baseline visit and were remotely supervised by a study coordinator via videoconferencing during the first five sessions. Treatment was facilitated and tracked on an online treatment portal, and adverse events were assessed daily through REDCap questionnaires. For additional details on the tDCS sessions and parameters, please see Supplementary Methods.

### Safety, feasibility and compliance

Adverse events were assessed after each at-home tDCS session using an adverse event questionnaire [32], where participants were asked to rate the severity of potential adverse events (e.g., not present, mild, moderate, severe) during the stimulation. Participants were able to contact the study team at any time during their participation in the study. Outcome measures related to feasibility of at-home tDCS treatment in PASC patients include the percentage of completed at-home sessions, participant retention rate, and stimulation tolerability.

### Cognitive tests

We assessed cognitive performance at each in-person lab visit using the NIH Toolbox Cognition Battery to evaluate cognitive flexibility, working memory, processing speed, and episodic memory [31,33]. For details on these tests, please see Supplementary Methods.

### Eriksen Flanker Task

Participants completed the EFT during EEG acquisition at each study visit [34]. Reaction time (RT) and accuracy measures from this task were used to evaluate inhibitory control. EFT primarily measures the ability to detect, resist and resolve distracting interference. For each trial of the EFT, participants were asked to respond to the direction of a central arrow that is surrounded by flanker arrows, which were either all in the same direction as (congruent) or in the opposite direction (incongruent) of the central arrow (Fig. S1). Participants responded by pressing either the left or the right arrow key corresponding to the direction of the central arrow ignoring the flanking arrows. Each task run consisted of two blocks of 70 trials (140 total), with 2 congruent trials for every 1 incongruent trial to enhance the difficulty of conflict detection. Participants were given the chance to practice a shortened version of the task until they felt comfortable with the instructions and controls before data collection. Response accuracy and reaction time (RT) during correctly responded trials were assessed as cognitive outcomes in this task.

### EEG acquisition and preprocessing

A 64-channel BrainAmp system (Brain Products, GmbH, Germany) was used to record EEG data during performance of the EFT. Task stimulus onsets and responses were time-stamped in the EEG recording for the analysis of the event-related potentials (ERPs). EEG was recorded using Ag/AgCl electrodes at a sampling rate of 2500 Hz. Offline preprocessing was performed using FieldTrip toolbox [35]. EEG data were first downsampled to 500 Hz and referenced to the average of left and right mastoid. The data then underwent high-pass filtering at 0.1 Hz and low-pass filtering at 25 Hz, as well as notch filtering at 60 Hz to eliminate line noise. The majority of the EEG recordings inadvertently included continuous 5 Hz sinusoidal test signals from the amplifier, which were removed through PCA-based regression, as well as a notch filter at this frequency. In addition, Artifact Subspace Reconstruction (ASR) tool in EEGLAB was utilized to automatically remove large-amplitude artifacts with *ChannelCriterion* set to 0.9 and *BurstCriterion* set to 25 [36]. EFT trials were epoched within a time range of 500 ms before and 1000 ms after the onset of the “Flanker + Target” epoch (Fig. S1). The mean of the pre-stimulus (center arrow) baseline (from 400 ms to 0) was subtracted from the ERP waveform. The ERPs were then averaged for each task condition (congruent/incongruent) and for correct and incorrect trials separately. Please see Supplementary Methods for details on ERP and functional connectivity analyses.

### Statistical analysis

For the NIH Toolbox cognitive outcomes, we primarily assessed the interaction between treatment condition (Active vs. Sham) and time point (Baseline, Week 1, Week 4, Week 8). These cognitive outcomes were normalized performance scores from the NIH toolbox tests as measures of cognitive flexibility, working memory, processing speed, and episodic memory that were corrected for age, gender, race and education level. These outcomes were tested in a generalized linear mixed model (GLMM) with fixed effect factors Treatment (Active, Sham), Timepoint (Baseline, Week 1, Week 4, Week 8) and the interaction between these two factors, as well as the random effect factor Subject to account for baseline differences among subjects. GLMMs provide a framework to model longitudinal data that is robust to unbalanced or missing data points [37]. Those outcomes showing a significant *Treatment X Timepoint* interaction were identified as potential behavioral targets for tDCS in the Long COVID population (p<0.05). The EEG outcomes were amplitude and latency of the ERP components N200 and P300, as well as the functional connectivity (wPLI) between the stimulation site (F3) and the parietal electrodes (P3, Pz, and P4). The GLMM described above was used to test the significance of the *Timepoint X Treatment* interaction on these outcomes.

The main behavioral outcome measures for the EFT were RT during correct trials and response accuracy. To capitalize on the rich trial-level data from the EFT and to account for different learning rates among participants, we modeled behavior at each trial using GLMMs. In our model, trial number and subject ID were included as random effect factors, whereas *TaskCondition* (Congruent, Incongruent), *Treatment* (Active, Sham), and *Timepoint* (Baseline, Week 1, Week 4, Week 8), as well as the interaction among these three factors were added as fixed-effect factors. The significance of the interaction among these terms was tested (p<0.05), which represented whether the effect of the stimulation was different for different task conditions that underlie distinct cognitive mechanisms. Additionally, we assessed another model that only included the incongruent task condition, thus did not have the TaskCondition factor, but all other factors remained identical to the above model. This allowed us to assess cognitive control-specific effects of the treatment.

## Results

### Tolerability and adverse events

Among the 35 randomized participants, only 3 (8.6%) did not pass the tolerability test during the baseline visit and were discontinued. The percentage of sessions with reported adverse events is shown for each treatment group in Fig. S2. The adverse events were generally expected, and their occurrence did not differ between the treatment groups. For further details, please see Supplementary Results.

### Behavioral results

#### NIH Toolbox tests

Fig. 2 depicts the changes in NIH Toolbox cognitive test scores during the 8-week study period. In the respective GLMMs for the NIH Toolbox tests, none of the *Treatment* X *Timepoint* interactions reached significance when all timepoints were considered jointly (p>0.1), indicating that the treatment effects did not systematically differ across timepoints. For *cognitive flexibility*, this interaction term was significant at week 8, indicating a localized change in the treatment effect at week 8 relative to baseline (β=9.02; 95% CI, 0.8 to 17.2; p=0.032). A two-sample t-test at week 8 also revealed a significant difference between the active and sham groups (p=0.037). For *working memory*, the *Treatment* X *Timepoint* interaction was at trend-level significance (β=5.73; 95% CI, -0.72 to 12.2; p=0.08) at week 8 in the GLMM, and a two-sample t-test at week 8 revealed a significant difference between the groups (p=0.032). The GLMMs did not reveal any significant *Treatment* X *Timepoint* interaction or significant group effect at any timepoint for *processing speed* and *episodic memory* (p>0.1).

**Figure 2.**
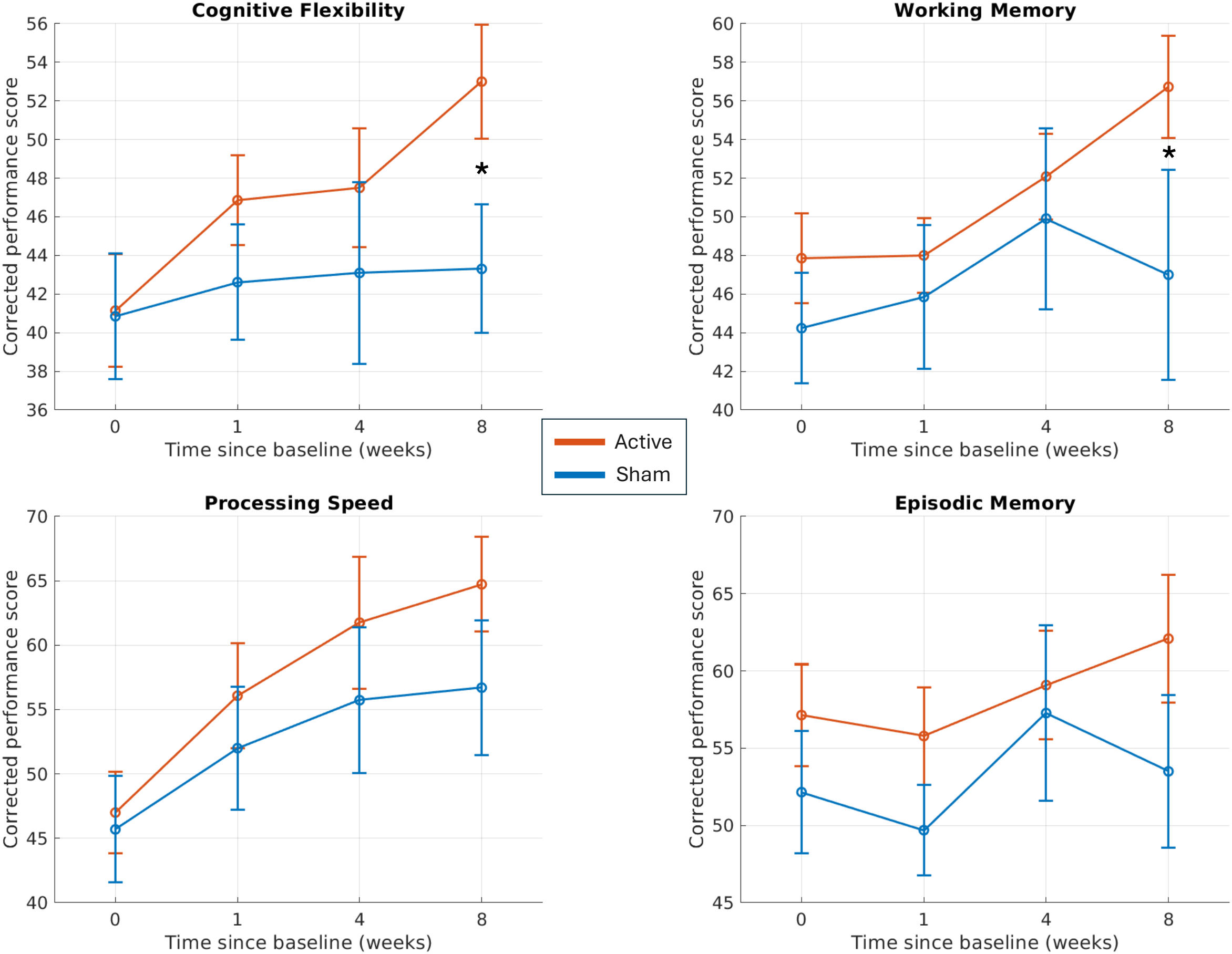
NIH Toolbox Cognition Outcomes. Fully corrected performance scores from 4 cognitive tests in the NIH Toolbox are shown per group at baseline and 3 follow-up timepoints. *Treatment* X *Timepoint* interaction was significant at week 8 for cognitive flexibility, indicating that group difference for this outcome was different at this timepoint compared to baseline (p<0.05). Between-group differences were also significant (indicated by asterisks) at week 8 for cognitive flexibility and working memory. Error bars depict the standard error of the mean.

### Eriksen Flanker Task Outcomes

In the GLMMs of the behavioral outcomes in the EFT, trial number was included as a random effect. Two separate models were built: 1) a model that included both congruent and incongruent task conditions, 2) another model that only included the incongruent task condition as fixed-effect factors. The analysis of the first model revealed a significant *Treatment* X *Timepoint* X *TaskCondition* interaction for *reaction time* (F(3, 11873) = 3.84, p=0.009), suggesting that the *Treatment* X *Timepoint* interaction was significantly different for congruent and incongruent conditions (Fig. 3). The second model involving only the incongruent condition revealed a trend-level interaction between *Timepoint* and *Treatment* for *reaction time* (F(3, 3876) = 2.18; p=0.088). This interaction was significant at week 1 (β=-17.4; 95% CI, -32.9 to -1.9; p=0.028), indicating a rapid effect of tDCS on reaction time, which seemed to disappear at week 4 and week 8 timepoints. For *accuracy*, the model including both task conditions revealed that the *Treatment* X *Timepoint* X *TaskCondition* interaction was not significant (p>0.1). *Treatment* X *TaskCondition* interaction was at trend-level (β=0.07; 95% CI, -0.01 to 0.14; p=0.09) at week 8, suggesting that the difference in *accuracy* between the two task conditions is different at trend-level significance between the groups at this timepoint (seemingly driven by a trending improvement in the active group during incongruent trials). The GLMM including only the incongruent condition did not reveal a significant *Treatment* X *Timepoint* interaction at any of the timepoints for *accuracy* (p>0.1).

**Figure 3.**
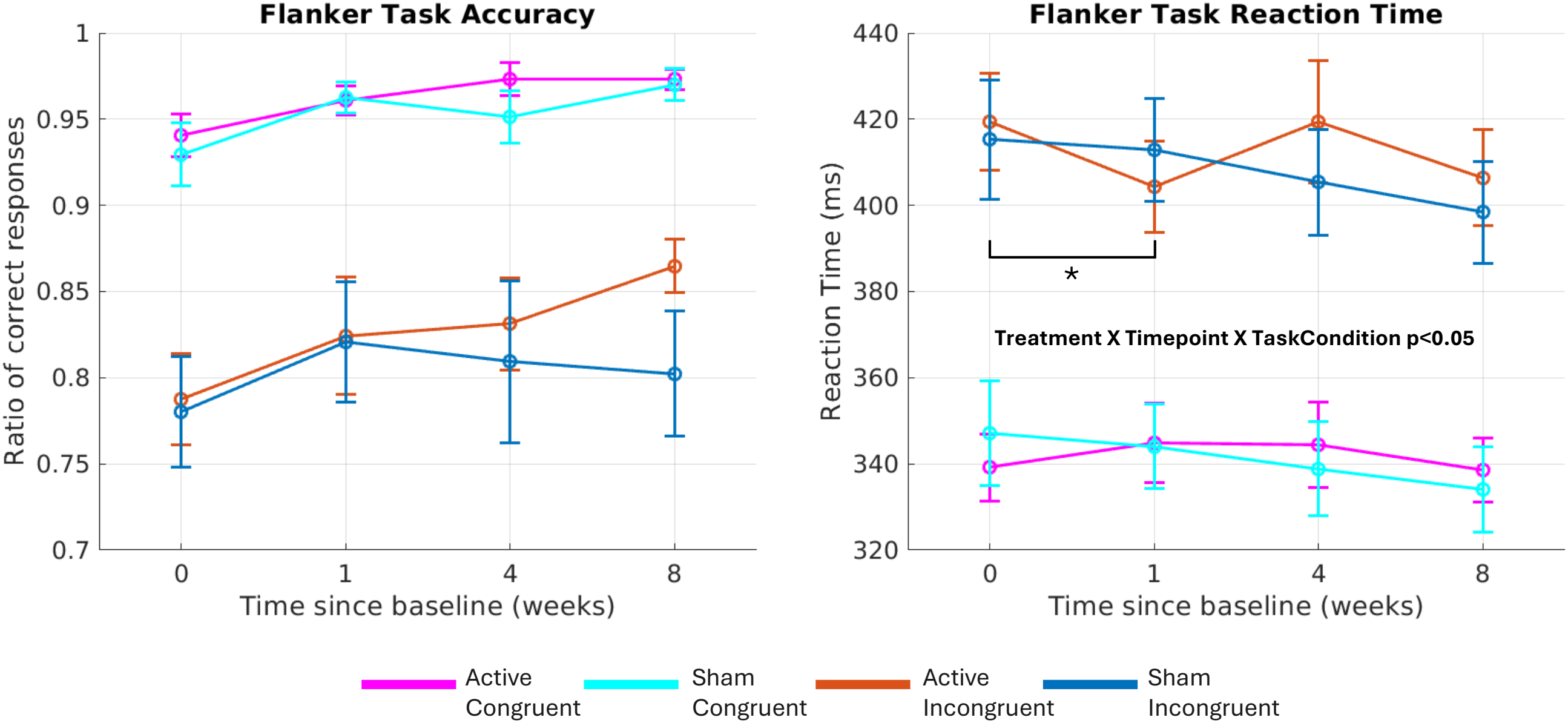
Eriksen Flanker Task Behavioral Outcomes. Mean accuracy and reaction time are illustrated per group for both congruent and incongruent trials of the EFT at baseline and 3 follow-up timepoints. *Timepoint* X *Treatment* X *TaskCondition* interaction was significant for reaction time, mainly driven by faster responses to incongruent trials at 1-week follow-up. *Treatment* X *Timepoint* interaction was significant for the incongruent condition at week 1 relative to baseline (p<0.05). Error bars depict the standard error of the mean.

### EEG results

#### Baseline EEG correlates of cognitive control performance

Given the role of N200 and P300 on conflict detection and cognitive control [27], as well as the role of theta fronto-parietal connectivity [30,38], our analyses focused on these EEG metrics. Using the EEG data acquired at baseline (i.e., prior to any stimulation sessions), we assessed the cross-sectional correlations between these EEG features and cognitive control performance in the EFT, reflected in *accuracy* and *reaction time* during incongruent trials (Fig. 4). Both N200 latency and P300 latency nominally correlated with *reaction time* (p=0.012 and 0.027 respectively), whereas P300 latency exhibited an inverse correlation with *accuracy* at trend level (p=0.053). The amplitude of the ERPs did not reveal significant correlations with any of the behavioral outcomes (p>0.1). Left hemisphere fronto-parietal connectivity (F3-P3) in the theta frequency range (4-8 Hz) correlated neither with *accuracy* nor with *reaction time* (p>0.1) in a 0.55s time window of interest (from flanker onset to average response time). However, the connectivity was strongly correlated with *accuracy* during incongruent trials (p=0.002) when averaged across the whole trial (0-1 s). The correlation between connectivity and *reaction time* was not significant for either time window (p>0.1). Table S1 depicts all correlations between cognitive outcomes and EEG measures at baseline.

**Figure 4.**
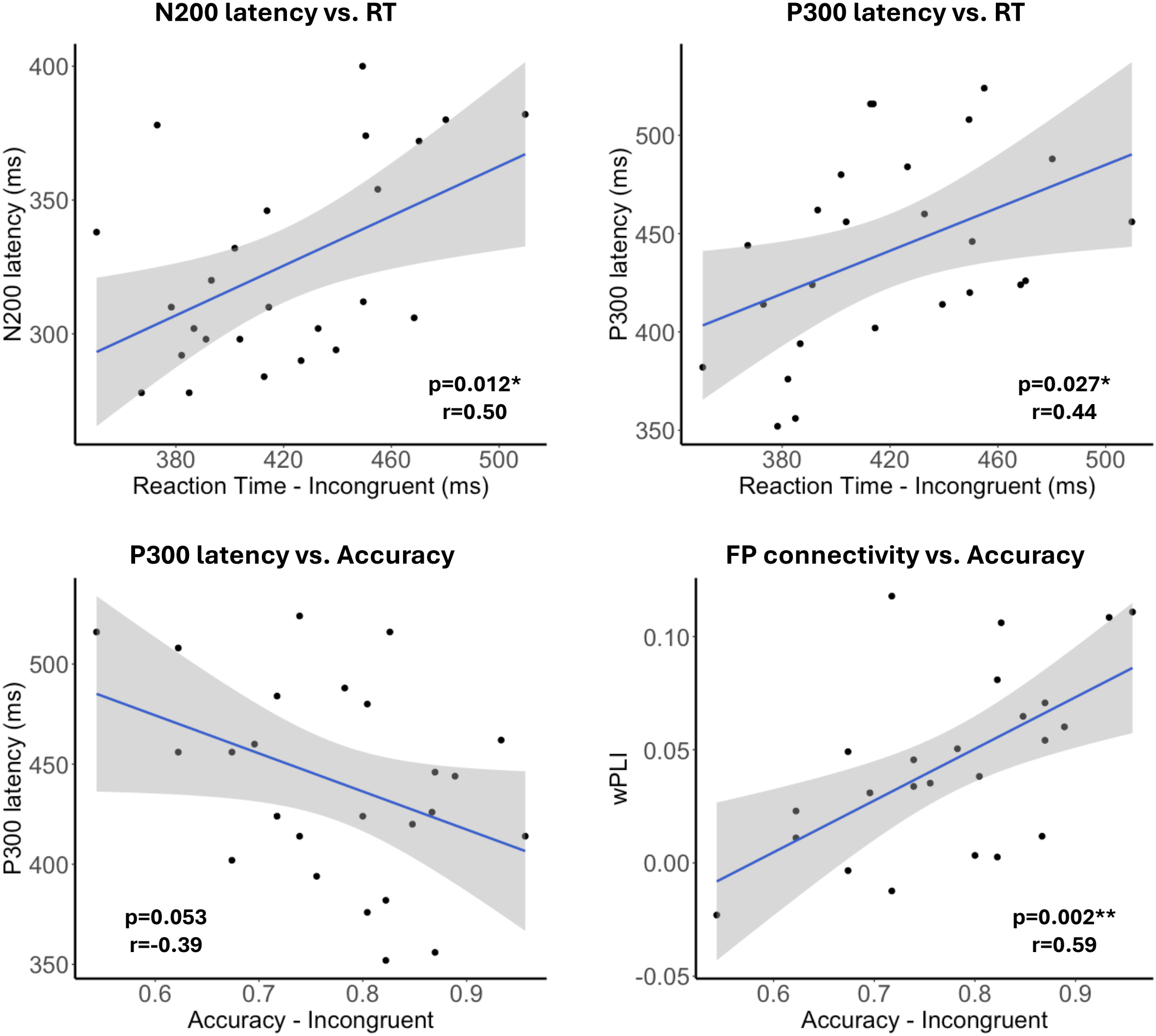
Relationships between EEG features and EFT performance at baseline. Cross-sectional correlations between EEG markers and accuracy or reaction time during the incongruent condition of the EFT are depicted. While ERP latencies were correlated with reaction times, theta fronto-parietal connectivity (measured via debiased wPLI) was significantly correlated with accuracy during incongruent trials. Single asterisk (*) denotes nominal correlations, whereas double asterisks (**) represent significant correlations corrected for multiple comparisons.

### Effects of the stimulation on ERP measures

Fig. 5A depicts the average ERPs in the vicinity of the anodal stimulation site (F3, AF3) measured before and after the 4-week treatment period. While participants in both groups showed increasing trends in P300 amplitudes, these changes were not significant. The P300 amplitude changes appeared stronger on the stimulated side in the active group (Fig. 5B). The GLMMs revealed a significant *Treatment* X *Timepoint* interaction for N200 latency (F(3,60.8) = 2.97; p=0.039) when all timepoints were considered jointly (Fig. 5C). This interaction was also significant at week 4 (β=-31.4 ms; 95% CI, -55.1 to -7.7; p=0.01), indicating that the difference in N200 latency between the groups was significantly different at week 4 relative to baseline (with latency decreasing in the active group). *Treatment* X *Timepoint* interaction was nonsignificant (p>0.1) for all other ERP outcomes (Fig. S3). Please see Supplementary Results, Fig. S4 and Fig. S5 for ERPs from the midline electrodes and for an analysis on response biomarkers.

**Figure 5.**
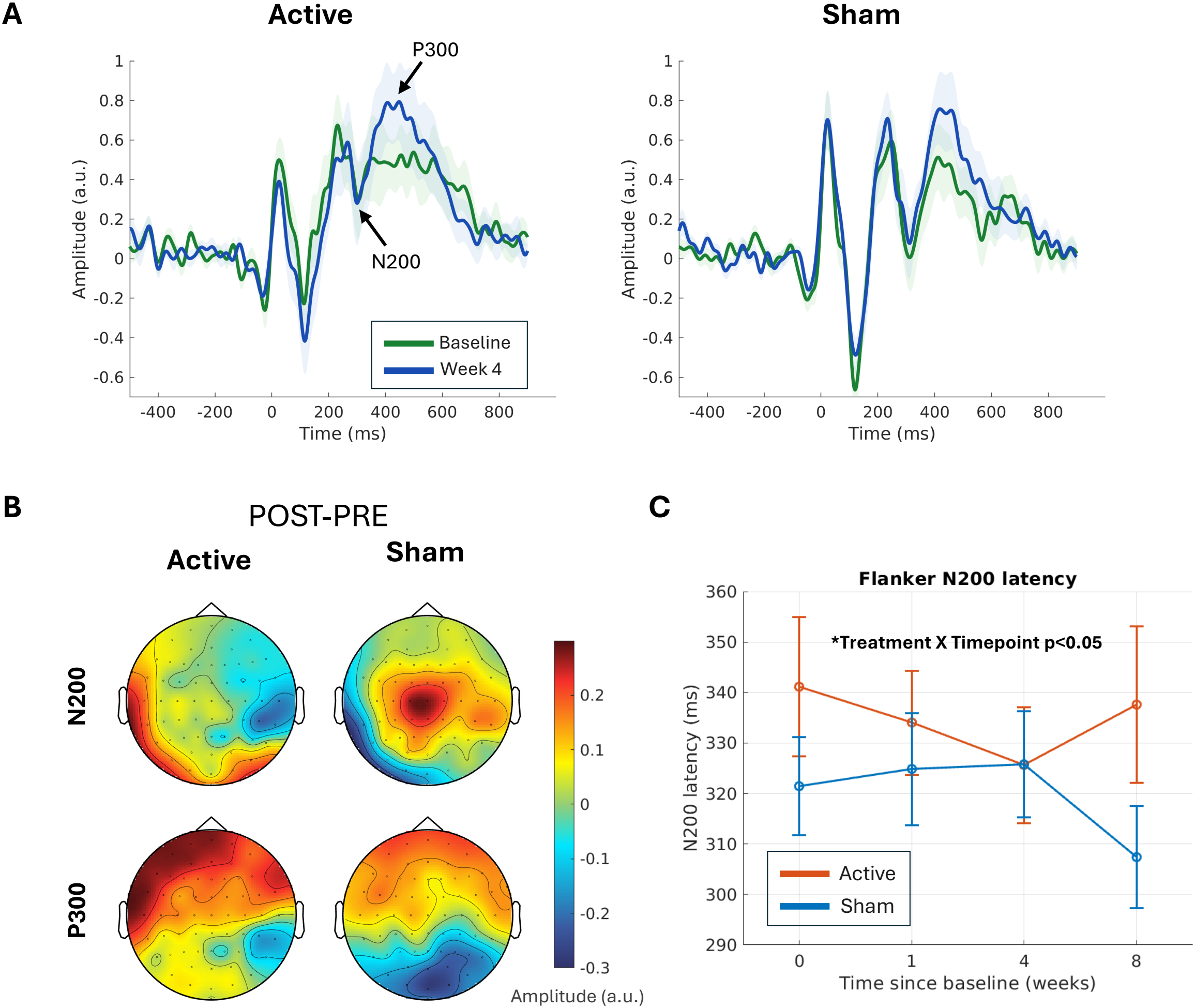
ERP Outcomes. A) Group-averaged ERP waveforms time-locked to the onset of the “Flanker + Target” epoch during incongruent trials are illustrated per group at baseline and at 4-week follow-up (end of treatment). Both groups showed an increasing trend in P300 amplitudes. Shaded areas depict the standard error of the mean. B) Post-Prestimulation (comparing week 4 to baseline) ERP topographic difference maps are shown for N200 (250-380 ms) and P300 (350-550 ms) time windows. The amplitude changes did not differ between the groups. C) *Treatment* X *Timepoint* interaction was significant for the latency of the N200 component mainly driven by a decrease in latency in the active tDCS group from baseline to week 4 (p<0.05). Error bars depict the standard error of the mean.

### Effect of the stimulation on functional connectivity

We analyzed fronto-parietal connectivity (i.e., between the stimulated site F3 and parietal channels) during a key epoch of the Flanker task (Fig. 6A). The changes in baseline-normalized wPLI in the theta range (4-8 Hz) throughout treatment are depicted for both groups (Fig. 6B) and the time-frequency representations are illustrated for baseline and week 4 timepoints (Fig. 6C). The greatest tDCS-induced increase in connectivity occurred in the theta range (4-8 Hz) after the Flanker onset in the active group. A GLMM of wPLI between left fronto-parietal electrodes (i.e., F3 and P3) in this frequency range over the 0.55-s time window revealed a significant *Treatment* X *Timepoint* interaction at week 4 (β=0.11; 95% CI, 0.003 to 0.22; p=0.045), suggesting that difference in wPLI between the groups significantly changed at this timepoint relative to baseline (driven primarily by the increase in the active group). This interaction was at trend level for wPLI between F3-Pz (p=0.062) and nonsignificant for wPLI between F3 and P4 (p>0.1).

**Figure 6.**
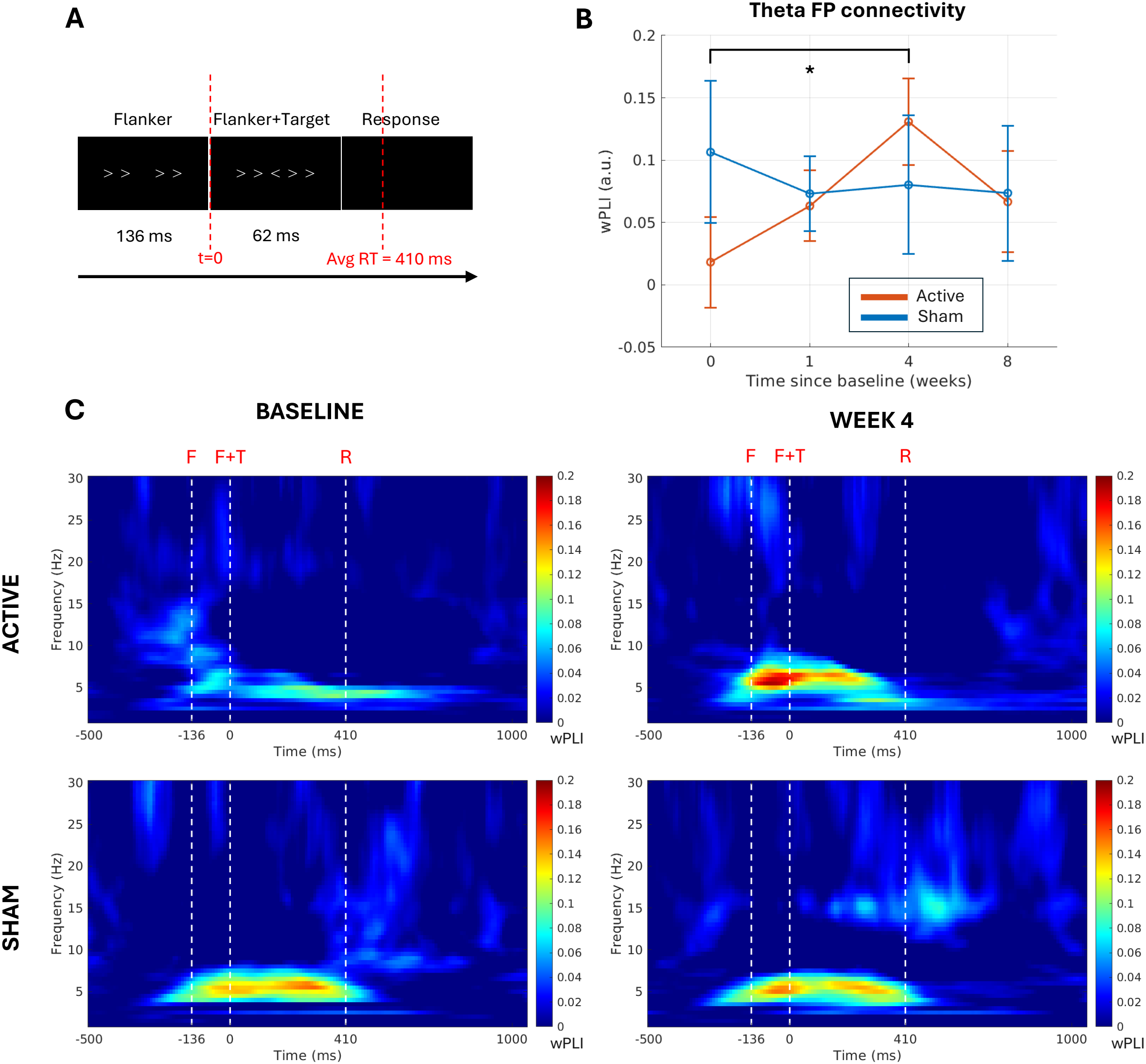
Theta fronto-parietal (FP) connectivity. A) The onset and timing of main events in Flanker task trials are shown. B) Left hemisphere theta fronto-parietal connectivity (measured via debiased wPLI between F3 and P3) during incongruent trials is depicted at baseline and 3 follow-up timepoints. Left FP connectivity steadily increased in the active group during the treatment period. *Treatment* X *Timepoint* interaction was significant at week 4 (p<0.05). Error bars indicate the standard error of the mean. C) Time-frequency plots demonstrate a localized increase in theta-range FP connectivity during the incongruent trials of the EFT, which is enhanced after 4 weeks of tDCS treatment.

## Discussion

In this double-blind, randomized, sham-controlled trial, we assessed the feasibility, tolerability, and potential safety and effectiveness of a 4-week home-based tDCS treatment targeting the left DLPFC on cognitive deficits in PASC patients. Our results demonstrate that home-based tDCS is feasible, tolerable and has a favorable safety profile in PASC. Our findings suggest that prefrontal tDCS improves certain aspects of executive function including cognitive flexibility and working memory, and that it is associated with a protracted effect on these outcomes increasing at the end of the treatment. The stimulation also resulted in rapid improvement in response times; however, this effect was not sustained through the end of treatment. The most pronounced EEG effect was observed in fronto-parietal connectivity on the stimulated side with the active tDCS group showing steady increase until the end of the 4-week treatment period. Overall, our findings suggest that home-tDCS could be considered as a potential therapeutic tool for cognitive deficits in PASC.

As a remotely supervised intervention, home-tDCS offers convenient application by eliminating the need to travel to a clinic [39], and its efficacy has successfully been evaluated in large-scale clinical trials in other diagnoses [40]. With the essential safeguards and monitoring tools in place, home-tDCS could present a viable, pro-cognitive intervention for PASC. Our findings indicate that the vast majority of PASC patients tolerated the stimulation, as reflected in the adverse event outcomes which showed comparable occurrence between the treatment groups. Moreover, patients who attended at least one follow-up visit achieved >90% compliance rate (i.e., ratio of completed tDCS sessions). High compliance and tolerability suggest that home-tDCS protocols could be tested for efficacy in larger clinical trials in the PASC population.

In terms of cognitive outcomes, we found a protracted effect on cognitive flexibility and working memory with the between-group difference becoming significant after the end of the treatment. The time-course of the effect of tDCS interventions has been systematically investigated in other diagnoses and shown to demonstrate a gradual profile with the maximum effect often outlasting the treatment duration [41–43]. It is possible that the cumulative effect of repeated tDCS on network function underlying complex behaviors such as cognitive flexibility requires an extended temporal window to emerge. In contrast, we observed a rapid effect on response times during Flanker incongruent trials, which later disappeared. This pattern suggests that processing efficiency may be modulated earlier in the treatment, whereas higher order processes such as working memory and inhibition may require higher cumulative dose. Our behavioral results are consistent with some of the previous research that utilized tDCS to treat cognitive PASC symptoms [21,44], but also see [45]. Differences in methodology across these studies including tDCS target/montage, dose, and inclusion of cognitive training as part of the intervention may explain the discrepant findings.

Our EEG analysis revealed several markers that were associated with inhibitory control performance in the EFT at baseline and provided insight into possible mechanisms of modulation by tDCS. At baseline, latencies of both N200 and P300 ERP components correlated with reaction times during the incongruent condition of the EFT, where participants exhibiting shorter latencies responded faster. Both latency and amplitude of N200 and P300 have been linked to cognitive control in various tasks and populations [46–50]. N200 is thought to reflect conflict detection and the need to increase control, whereas P300 underlies post-conflict processing and response inhibition [51–53]. Therefore, it would be expected that reaction times are associated with the timing of these ERPs. Intriguingly, home-tDCS led to a decrease in N200 latency in the active group, a trend that continued through the end of treatment. This decrease in latency coupled with faster reaction times at 1-week follow-up in the active group suggests that tDCS enhanced the neural efficiency in networks underlying conflict detection [54].

In contrast to the rapid improvement in reaction times during inhibitory control, we observed a protracted improvement in cognitive flexibility and working memory in the active tDCS group. Our correlation analysis identified P300 amplitude as a potential response biomarker for these behavioral changes such that less increase (or even decrease) in P300 amplitude correlated with improvement in cognitive flexibility. This finding may indicate reduced reliance on P300-dependent, effortful control processes in the active group, perhaps as a result of the increased efficiency in conflict detection reflected in earlier N200 latency changes [55]. Previous studies have found hyperactivation in PASC and other infection-associated chronic conditions during task performance [56,57], suggesting compensatory mechanisms involved for optimal task performance. To the extent that PASC patients exhibit elevated or inefficient P300-dependent processing, the present findings may reflect tDCS-induced adaptive response during cognitive control. Neuroimaging studies incorporating control groups will be important to clarify this interpretation.

We also found a robust positive correlation between accuracy during the incongruent trials of the EFT and theta fronto-parietal connectivity at baseline, which is consistent with previous work linking frontal theta and theta fronto-parietal connectivity to cognitive control [30,58,59]. Participants in the active group in our study demonstrated greater increase in theta fronto-parietal connectivity on the stimulated side after treatment compared to the sham group. However, this increase was not correlated with tDCS-induced changes in cognitive performance. Thus, our results suggest that while wPLI reflects network function that supports cognitive control and can be modulated by tDCS, its modulation does not causally explain changes in cognitive performance. It is possible that the significant correlation at baseline reflects a trait-level relationship that does not translate into an association under intervention which may be constrained by responsiveness.

Our study had several limitations. Most notably, the small sample size in our study constrains the strength and generalizability of our conclusions, consistent with the exploratory, hypothesis-generating nature of the present study. Follow-up studies in larger samples are needed to confirm the effects reported here. Additionally, although home-tDCS showed promise on computerized cognitive tasks, the absence of real-world functioning measures made it difficult to determine whether the observed pro-cognitive effects translated into better functional outcomes in daily life. Larger clinical trials incorporating functioning-related outcome measures would help address these limitations.

Nevertheless, our well-balanced, demographically matched groups and the overall high-level compliance of the participants helped minimize the impact of these challenges.

To summarize, home-tDCS is a safe and tolerable intervention that is associated with improvements in several aspects of executive function in Long COVID patients. The most pronounced effects were found in cognitive flexibility and working memory, and exhibited a protracted trajectory underscoring the importance of cumulative dose. P300 amplitude emerged as a potential response biomarker for cognitive flexibility with a nuanced effect that may be specific to the pathophysiology underlying cognitive deficits in Long COVID. Our findings provide preliminary support for tDCS as a potential intervention for cognitive symptoms in PASC.

**Table 1.**
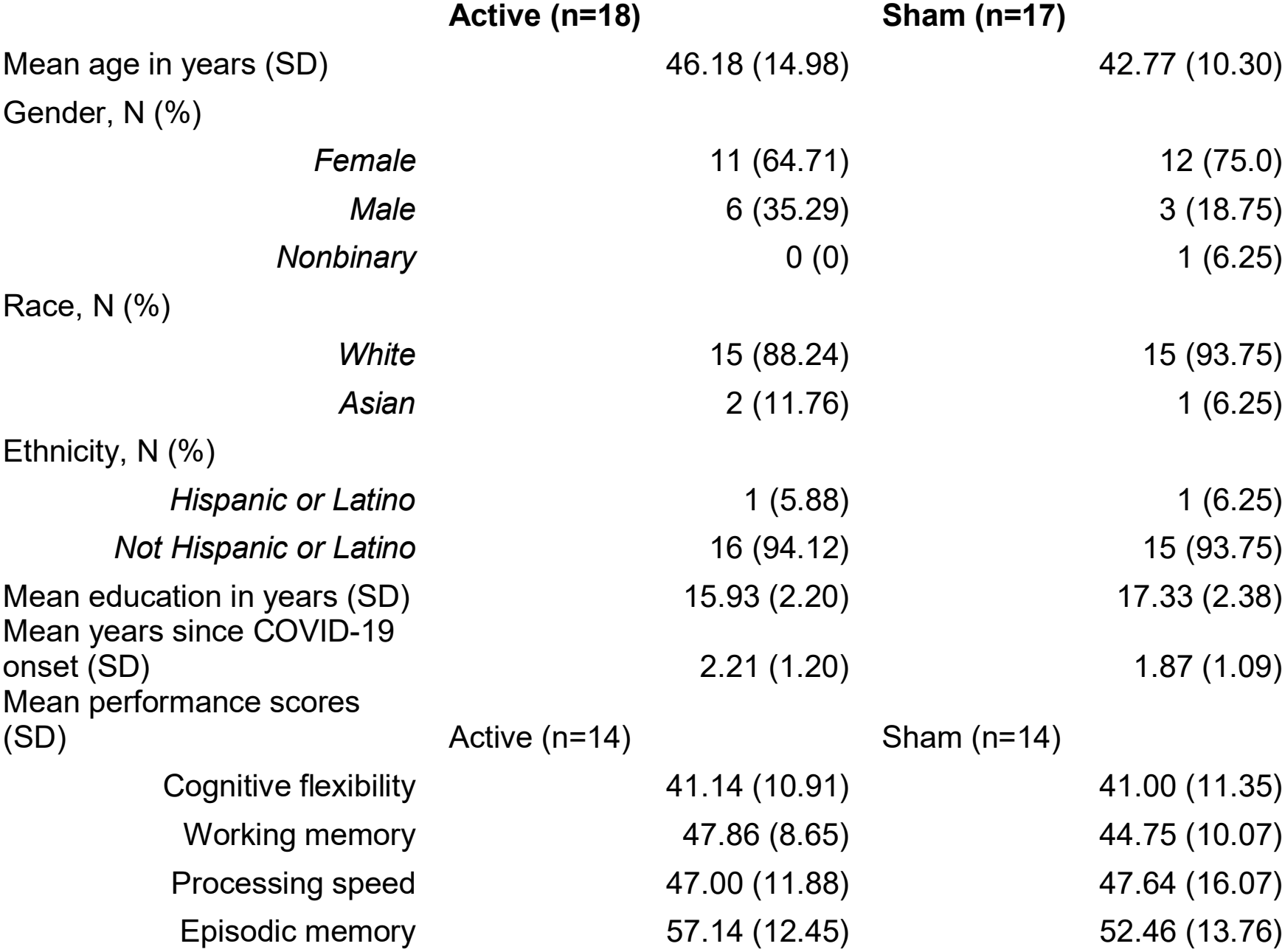
Participant characteristics at baseline.

## Data Availability

All data produced in the present study are available upon reasonable request to the corresponding author.

## CRediT authorship contribution statement

**Hamdi Eryilmaz:** Conceptualization, Methodology, Software, Validation, Formal analysis, Investigation, Resources, Writing – original draft, Writing – review & editing, Visualization, Supervision, Project administration, Funding acquisition. **Allyson Smith:** Formal analysis, Investigation, Data curation, Validation, Writing – original draft, Writing – review & editing, Project administration. **Alexandra O’Neill:** Formal analysis, Investigation, Data curation, Validation, Writing – review & editing, Project administration, **Yoonju Cho:** Methodology, Writing – review & editing. **Zeina Chemali:** Conceptualization, Resources, Writing – review & editing, Supervision. **Asif Jamil:** Conceptualization, Methodology, Software, Formal analysis, Writing – review & editing, Visualization, Supervision. **Joan Camprodon:** Conceptualization, Methodology, Validation, Formal analysis, Investigation, Resources, Writing – review & editing, Supervision, Project administration, Funding acquisition.

