## Supplement for "Neurophysiological Correlates of Cognitive Enhancement Following Home-Based Prefrontal tDCS in Post-Acute Sequelae of COVID-19"

**Title:**

**Supplementary Methods**

tDCS protocol

At the baseline visit, participants were trained on how to use the device and underwent a 5-minute test to ensure the full stimulation dose (2.0 mA for active stimulation) was tolerable. If participants were unable to tolerate 2.0 mA, an identical test was performed at 1.5 mA, and subsequently at 1.0 mA if necessary. If participants were unable to tolerate 1.0 mA, their participation was discontinued. Those participants who passed this initial test were provided with the study kit that included the tDCS device with batteries, headgear, a battery charger, and 5x5 cm disposable sponge electrodes. During the first week of the intervention, a member of the study team provided feedback on headgear placement and impedance check via videoconferencing. A study coordinator remained available for remote supervision throughout the treatment period in case a participant needed assistance. Active stimulation consisted of 2.0 mA of direct current stimulation (or a tolerated lower dose) for 30 minutes which included a 15-second ramp up from 0 mA to the tolerated stimulation intensity and a 15-second ramp down back to 0 mA at the end of the stimulation. Sham stimulation consisted of a 15-second ramp up/down period at the beginning and at the end of the stimulation session mimicking active tDCS but did not provide any current during the 30-minute stimulation duration.

NIH Toolbox Cognition Tests

*Cognitive flexibility (Dimensional Change Card Sort Test):* In this task, participants were presented with a target stimulus (picture of an object or an animal) which they needed to match to 1 of the 2 choices presented based on its color or shape. The criterion for each trial (i.e., “shape” or “color”) was displayed on the screen. The task was administered in 4 minutes involved 40 trials.

*Working memory (List Sorting Working Memory Test):* In this task, a series of stimuli was presented briefly (one at a time) on the screen for participants to memorize. Participants were then asked to verbally repeat the stimuli to the rater in order of size from smallest to largest. The task involved two memory loads such that all items were from a single category in load 1, whereas load 2 involved two categories. The test was completed in 7 minutes and scored by the number of correct trials.

*Processing speed (Pattern Comparison Processing Speed Test):* In this task, participants were asked to identify whether two images presented side by side were identical as fast as possible (via a button press). The test was scored by the number of correct trials completed in 90 seconds.

*Episodic memory (Picture Sequence Memory Test):* In this task, participants were presented with a sequence of pictures and accompanying audio input of activities that take place during an event. As the pictures were displayed and described one at a time, the computer placed them in chronological order into designated slots. The pictures were then shuffled into the center and the participants were asked to place them in the slots based on the chronological order presented to them. The task was administered in about 10 minutes.

ERP and functional connectivity analyses

Preprocessed and epoched EEG data for correctly responded trials were analyzed for ERP components and functional connectivity analysis using the Fieldtrip toolbox [1]. Focusing on the frontal channels and on the vicinity of the stimulated area (F3, AF3), we computed the amplitude of the N200 and P300 components, which were defined as the trough between 250-400 ms and the peak between 350-550 ms post-stimulus, respectively. These windows were slightly extended for a subset of participants, as the clear N200 trough and/or the P300 peak occurred narrowly outside these time windows. The latency was defined as the timepoint at which the peak or trough occurred. As part of the connectivity analysis, we calculated debiased weighted phase lag index (wPLI) between the target node (F3) and several parietal channels to assess the effect of the tDCS on fronto-parietal connectivity during task performance. Debiased wPLI is a robust and reproducible measure of connectivity that quantifies the phase lag between two distant signals while minimizing the effect of volume conduction and common sources [2,3]. Connectivity was computed over a 0.55-s period from the flanker onset (-0.136 s) to the average response time (0.41 s), for frequencies ranging from 1-30 Hz.

Analyses on EEG correlates of behavior and response biomarkers

To assess the EEG correlates of cognitive control performance cross-sectionally and to identify longitudinal response biomarkers, we analyzed (1) the relationships between baseline behavioral performance and EEG markers, and (2) the associations between changes in behavioral performance and changes in EEG markers from baseline to week 8. Extreme outliers for the EEG measures (greater or smaller than 3 standard deviations from the mean) were excluded. Based on this criterion, one datapoint for N200 amplitude, and another datapoint for fronto-parietal wPLI were excluded. Bonferroni correction was utilized for multiple correlation tests in each analysis (p<0.05).

**Supplementary Results**

Tolerability, protocol compliance and adverse events

Three of the 35 randomized participants (8.6%) did not pass the tDCS tolerability test during the baseline visit. These 3 participants tolerated none of the stimulation doses that were tested (2, 1.5 and 1 mA) and hence were discontinued. All remaining participants tolerated the full dose (2 mA) and started the at-home stimulation sessions. 4 (11.4%) participants discontinued shortly after their baseline visit. The remaining 28 participants completed a total of 720 at-home tDCS sessions, resulting in high protocol compliance (92%). The compliance rates did not differ between the treatment groups (92.3% for active, 91.3% for sham). 24 participants completed the entire course of treatment (i.e., 4 weeks), whereas 4 participants (2 in each group) partially completed it.

Across both groups, the most reported adverse events were tingling, difficulty concentrating, warmth sensation and headache (Fig. S2). The reported severity of adverse events did not significantly differ between the groups for any adverse event item (p>0.1). The prevalence of adverse events did not differ between the groups for any adverse event type (p>0.1). In two unanticipated events, two participants (one in the active, the other in the sham group) reported seeing a spark over one of the electrodes during a daily stimulation session. The participants did not report any tactile sensations or other behavioral adverse events associated with the spark. After these events, the devices were replaced and both participants continued their participation. The manufacturer inspected both devices and did not report any malfunction.

Effect of the stimulation on ERPs (midline electrodes)

Given the relevance of mid-frontal regions in cognitive control, we examined the effect of the stimulation on ERPs obtained from the midline electrodes (i.e., Fz, FCz). The GLMMs on these ERP outcomes revealed that the Treatment X Timepoint interaction was nonsignificant for all outcomes when all timepoints were considered jointly (p>0.1). This interaction was at trend-level significance for N200 latency at week 1 (β=-17.6 ms; 95% CI, -37.4 to 2.1; p=0.08), indicating that the difference in N200 latency between the groups was different at trend-level significance at week 1 relative to baseline. Treatment X Timepoint interaction was nonsignificant (p>0.1) for all other ERP outcomes and timepoints (Fig. S4).

EEG response biomarkers

In a correlation analysis, we examined the relationships between change in cognitive outcomes and change in EEG features from baseline to week 8 using all available data from participants across both treatment groups. These correlations are summarized in Table S2. Changes in *accuracy* and *reaction* *time* during incongruent trials of the EFT did not significantly correlate with changes in any ERP features (p>0.1). The scatterplots in Fig. S5 depict the relationships between changes in Flanker ERP features and changes in two NIH Toolbox cognitive domains across all participants. From baseline to week 8, changes in P300 amplitude showed a nominal inverse correlation with changes in *cognitive flexibility* (p = 0.005) and a trend-level negative correlation with changes in working memory. Changes in other cognitive outcomes were not significantly correlated with changes in other ERP features (p>0.1).

**Supplementary Tables**

**Table S1.** Relationships between cognitive control performance and EEG markers at baseline (Flanker task).

|  | **Flanker Accuracy**  **(Incongruent)** | **Flanker RT**  **(Incongruent)** |
| --- | --- | --- |
| **N200 amplitude** | r=0.02  p=0.91 | r=-0.03  p=0.88 |
| **N200 latency** | r=-0.13  p=0.55 | **r=0.50**  **p=0.012*** |
| **P300 amplitude** | r=-0.16  p=0.45 | r=-0.26  p=0.22 |
| **P300 latency** | r=-0.39  p=0.053 | **r=0.44**  **p=0.027*** |
| **FP connectivity** | **r=0.59**  **p=0.002**** | r=-0.23  p=0.28 |

**Table S2.** Correlations between change in cognitive outcomes and change in EEG markers from baseline to week 8.

|  | **Flanker Accuracy**  **(Incongruent)** | **Flanker RT**  **(Incongruent)** | **NIH Cognitive Flexibility** | **NIH Working Memory** | **NIH Processing Speed** | **NIH Episodic Memory** |
| --- | --- | --- | --- | --- | --- | --- |
| **N200 amplitude** | r=0.22  p=0.40 | r=0.64  p=0.12 | r=-0.31 p=0.22 | r=-0.09 p=0.73 | r=-0.05  p=0.86 | r=-0.09  p=0.74 |
| **N200 latency** | r=-0.04  p=0.87 | r=-0.14  p=0.60 | r=0.32  p=0.21 | r=-0.29  p=0.26 | r=0.03  p=0.90 | r=0.18  p=0.49 |
| **P300 amplitude** | r=-0.13  p=0.62 | r=0.002  p=0.99 | **r=-0.64 p=0.005*** | r=-0.48 p=0.052 | r=0.17  p=0.52 | r=0.11  p=0.68 |
| **P300 latency** | r=-0.24  p=0.35 | r=-0.02  p=0.94 | r=0.13  p=0.63 | r=-0.06  p=0.81 | r=0.07  p=0.80 | r=-0.01  p=0.97 |
| **FP connectivity** | r=-0.21  p=0.44 | r=0.01  p=0.98 | r=0.17  p=0.54 | r=0.32  p=0.25 | r=-0.24  p=0.39 | r=-0.05  p=0.87 |

**Supplementary Figures**

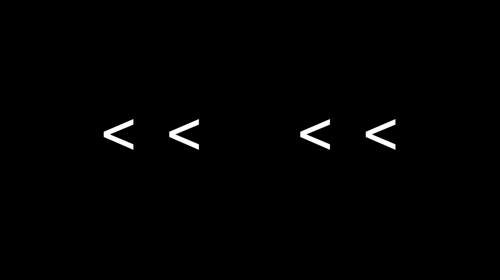

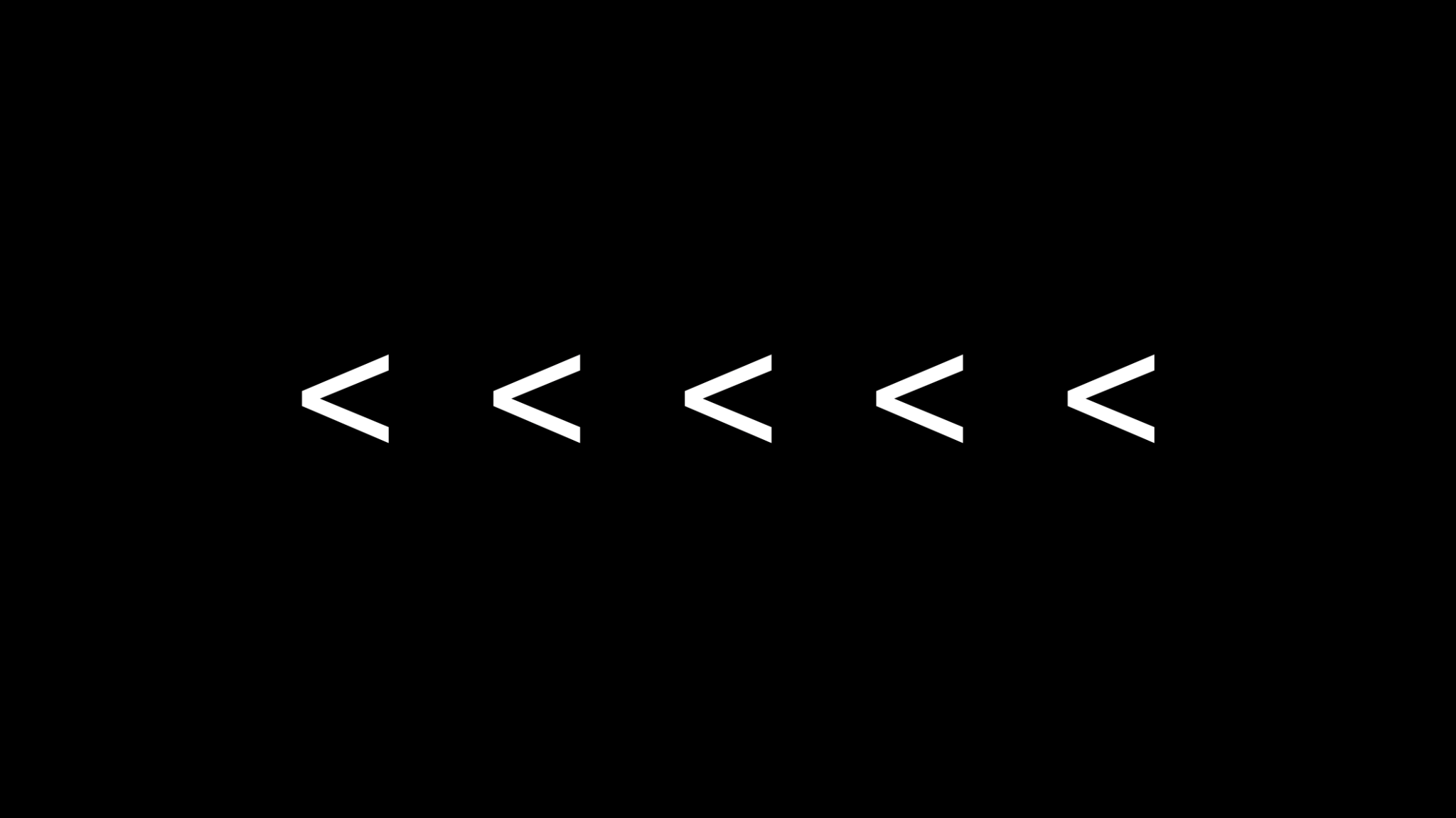

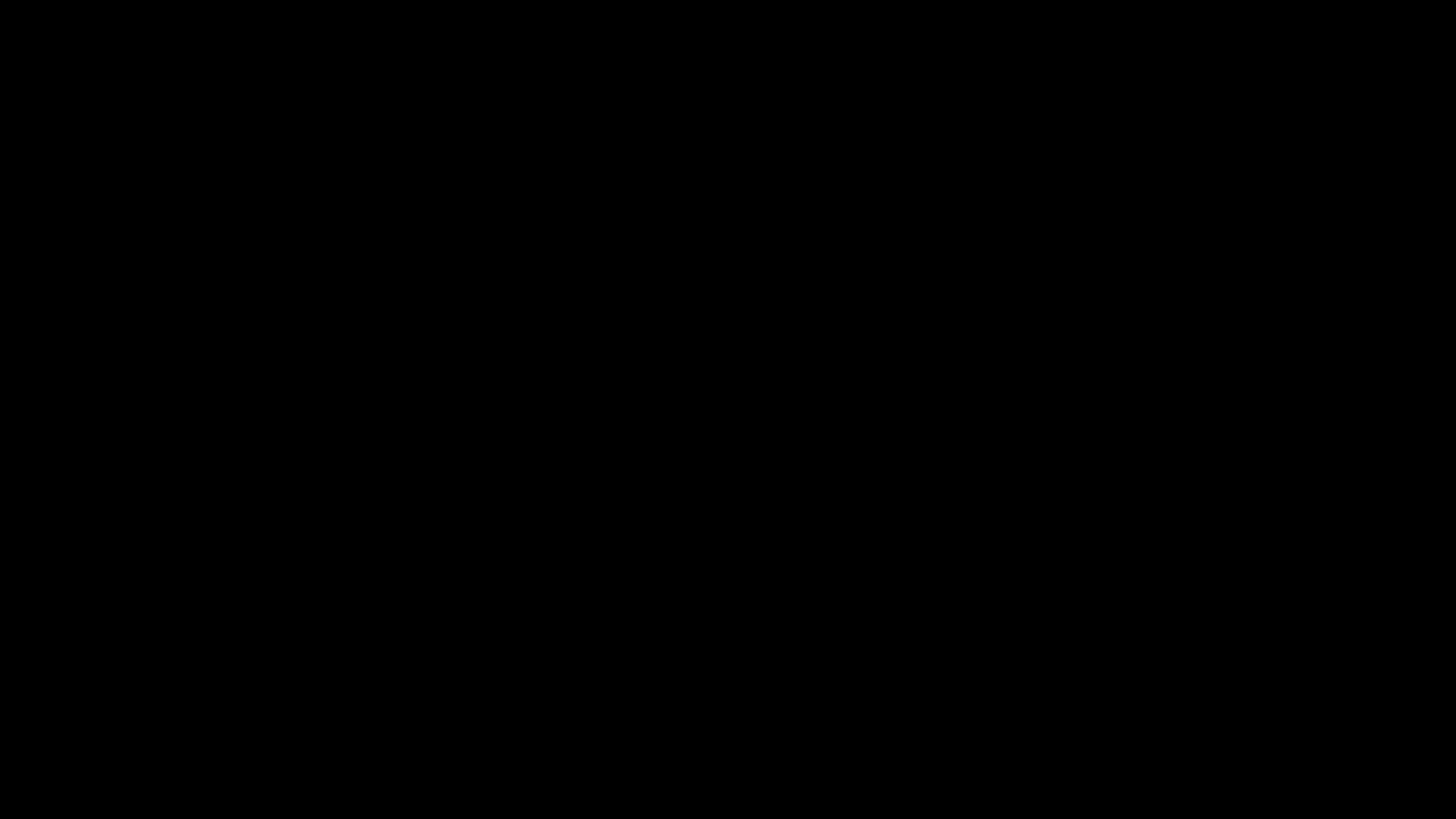

136ms

62ms

1400ms

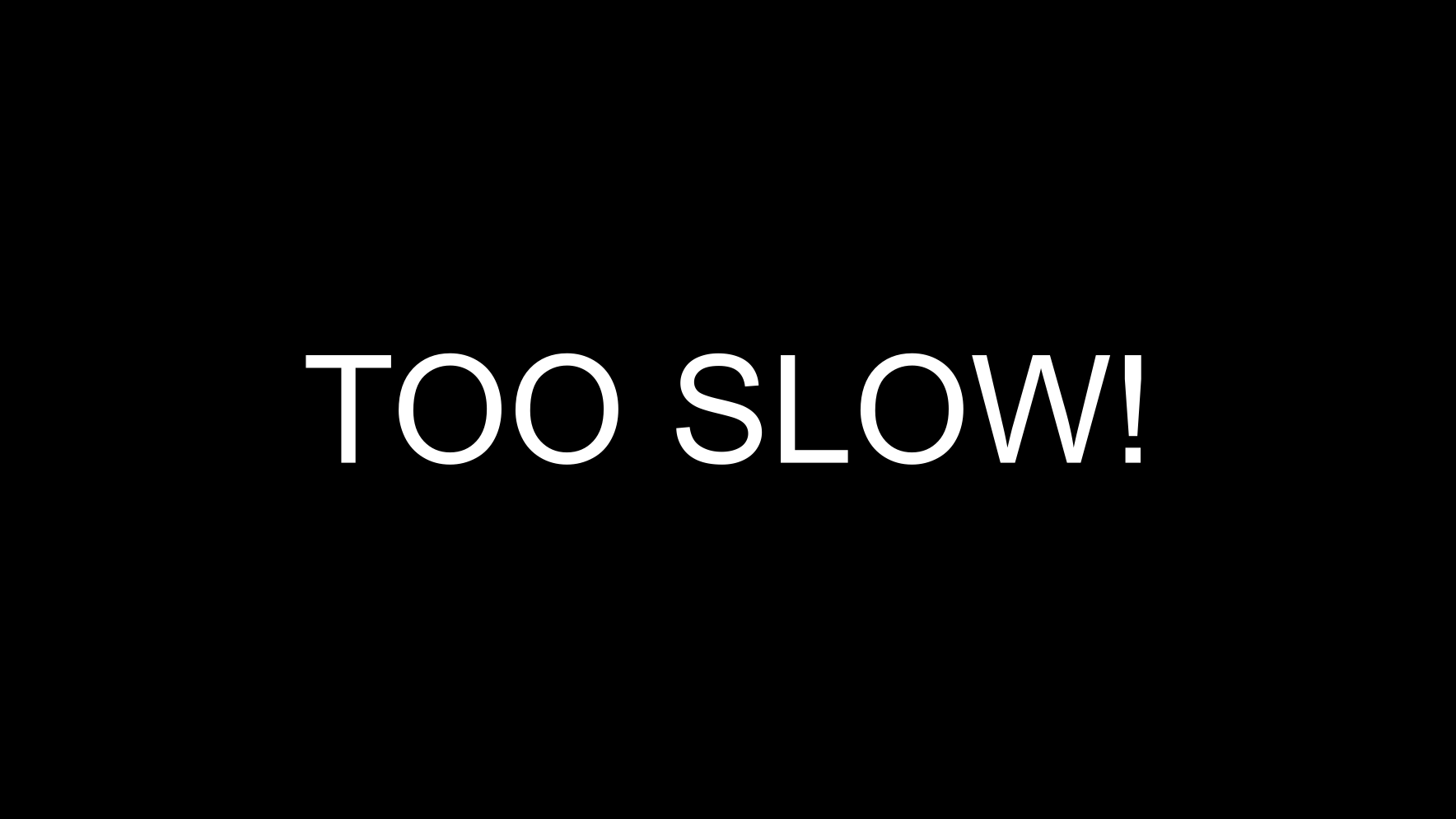

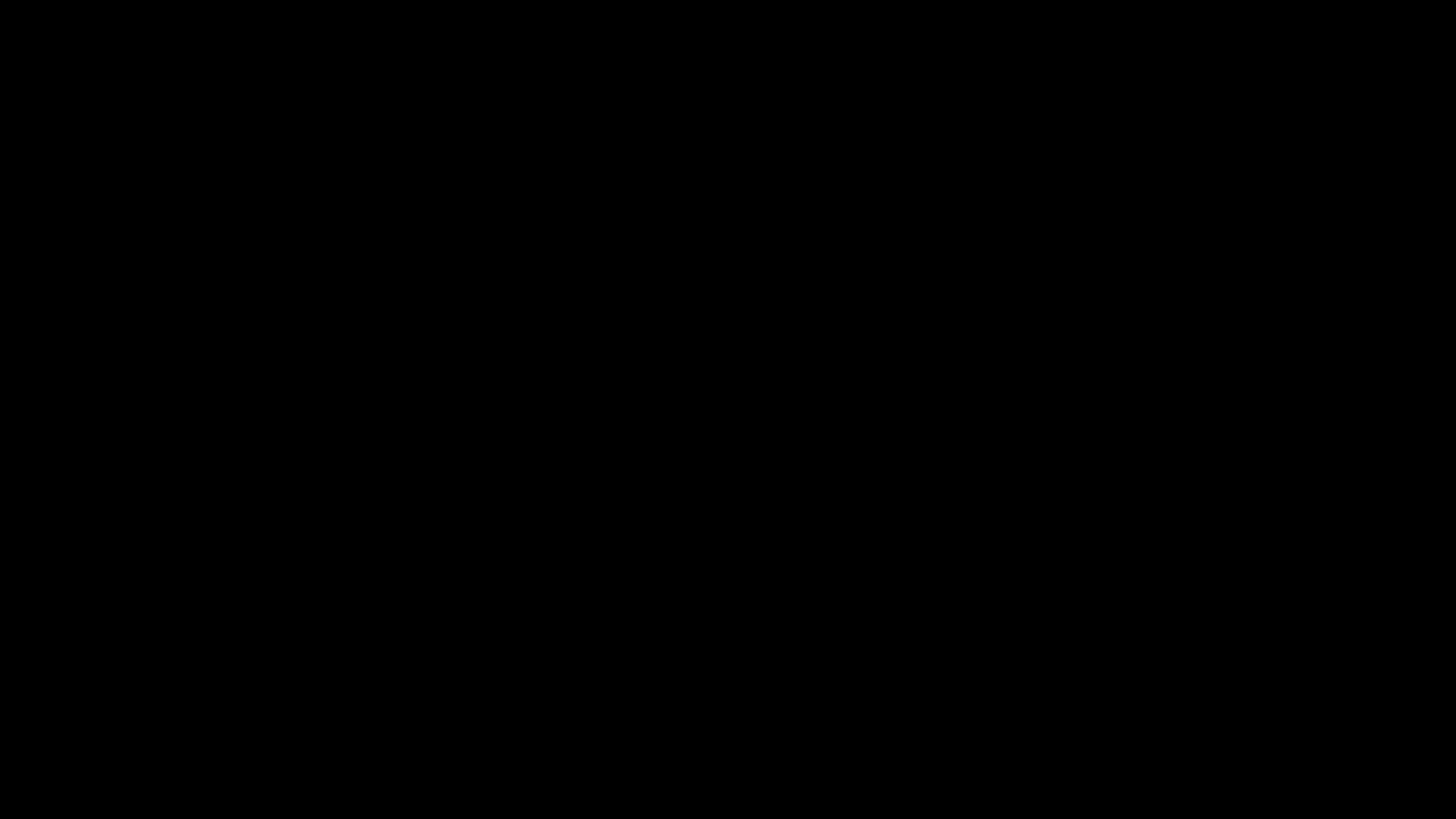

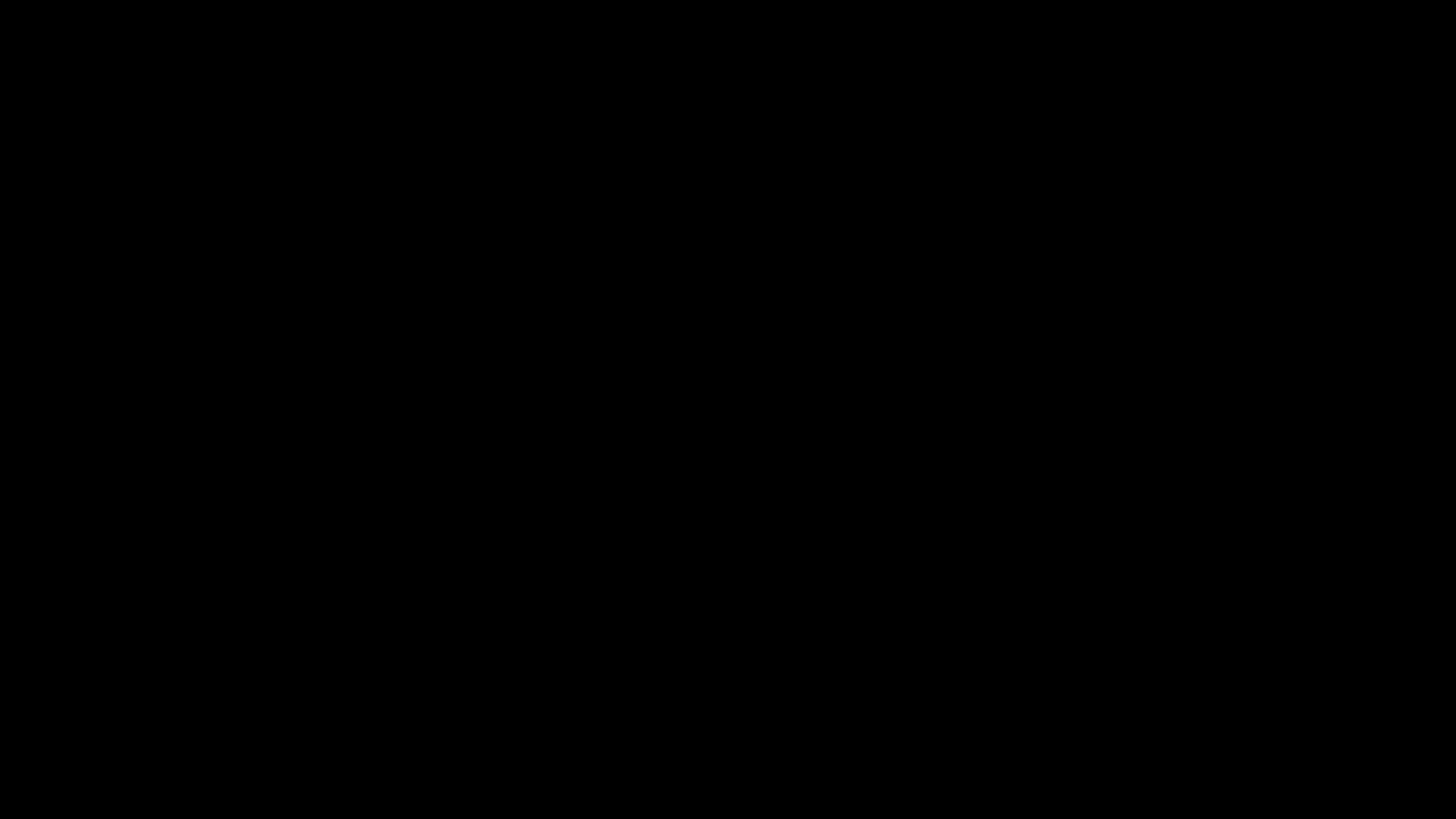

RT>600ms

RT<600ms

192ms/292ms/392ms

Feedback

292ms

.

.

.

ITI

Flanker

Flanker +

Target

**Figure S1.** Eriksen Flanker Task consisted of 140 trials with a 2:1 ratio for congruent and incongruent trials. Participants were first presented with Flanker arrows (136 ms) alone, which were then joined by the central target arrow (62 ms). The participants were instructed to press the key indicated by the target arrow ignoring the surrounding arrows. The time window for the response was 600 ms after the target onset. If the participant did not respond within this window, a screen reading “TOO SLOW!” was presented. If the response was in time, the blank screen remained on, followed by an intertrial interval (ITI) of varying duration to minimize habituation.

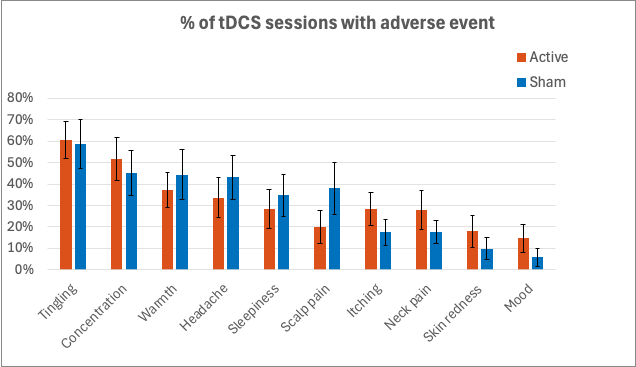

**Figure S2.** The frequency of adverse events reported by participants across 28 daily tDCS sessions is shown for each treatment group. Bars indicate the occurrence frequency (%) of the adverse event across sessions, averaged across participants in a group, whereas error bars represent the standard error of the mean.

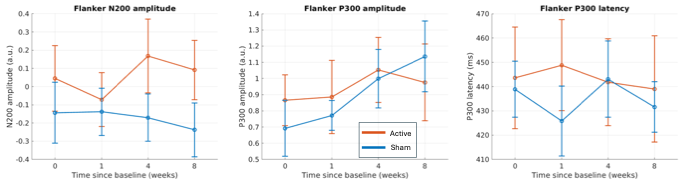

**Figure S3.** Event-related potential (ERP) features from the vicinity of the tDCS target (F3, AF3) during incongruent trials of the EFT are shown at baseline and follow-up timepoints. While *Treatment* X *Timepoint* interaction was not significant for these measures, we observed diverse patterns in amplitude and latency trajectories. Notably, P300 amplitudes showed an increasing trend in both groups during the treatment period.

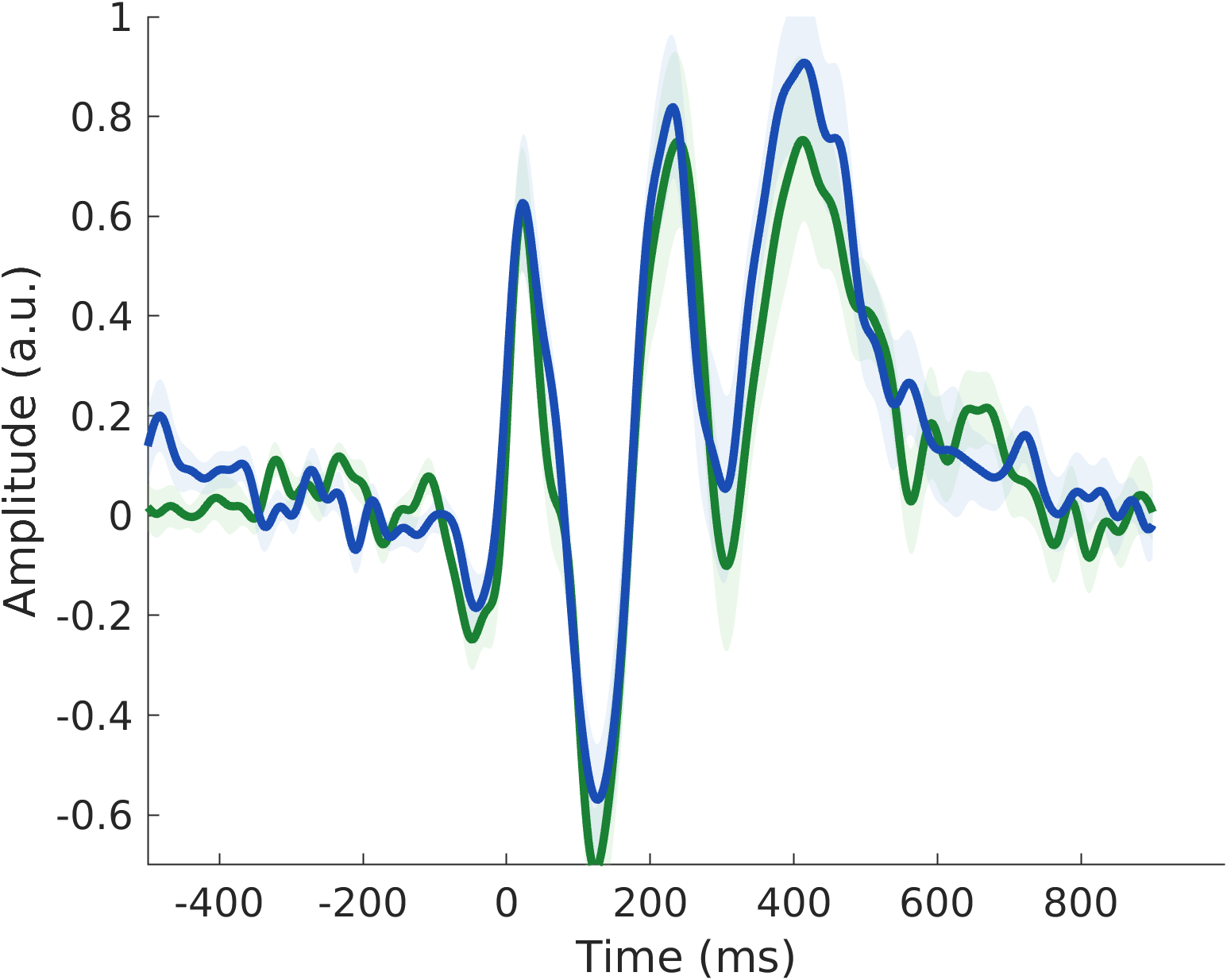

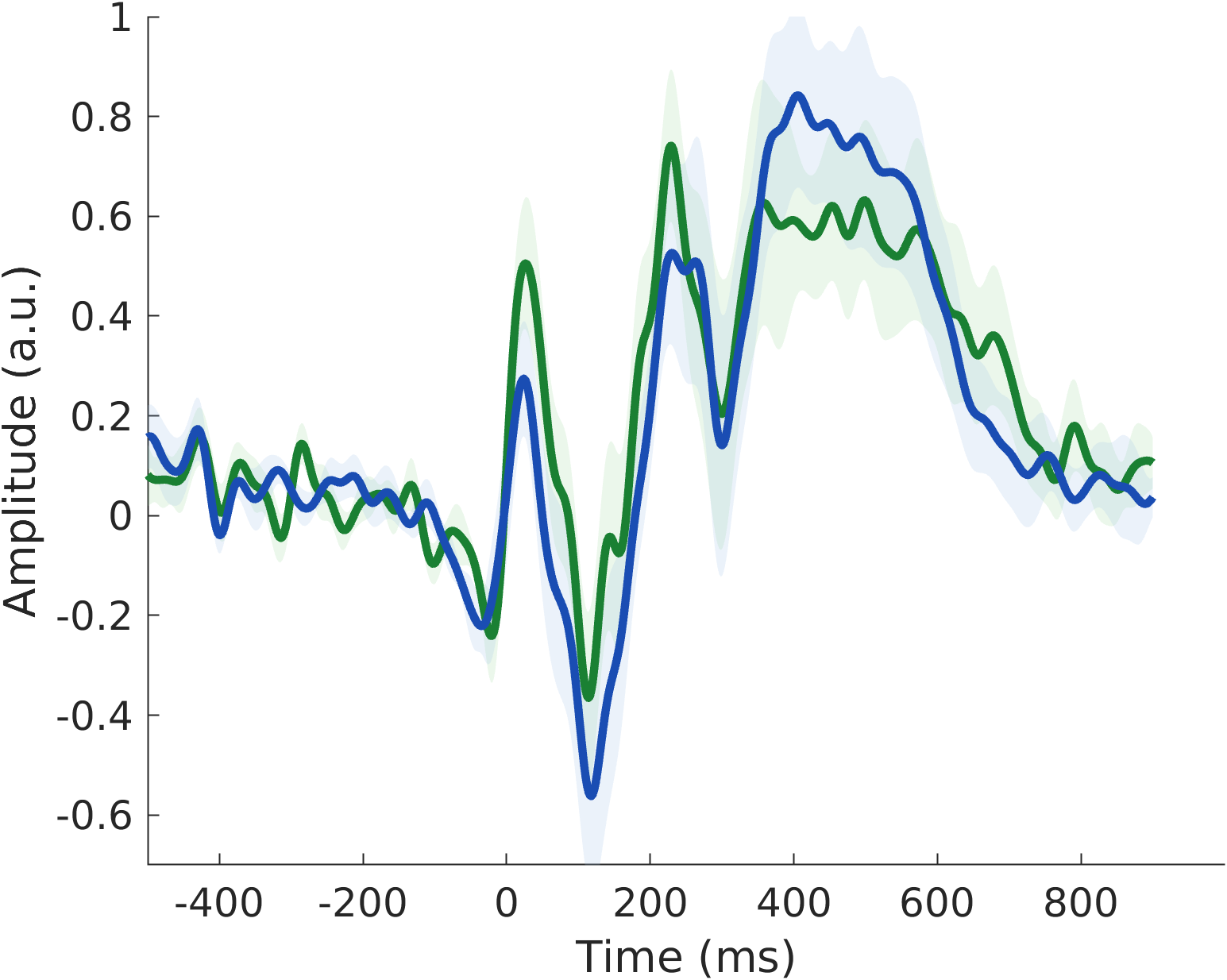

**Active**

**Sham**

N200

P300

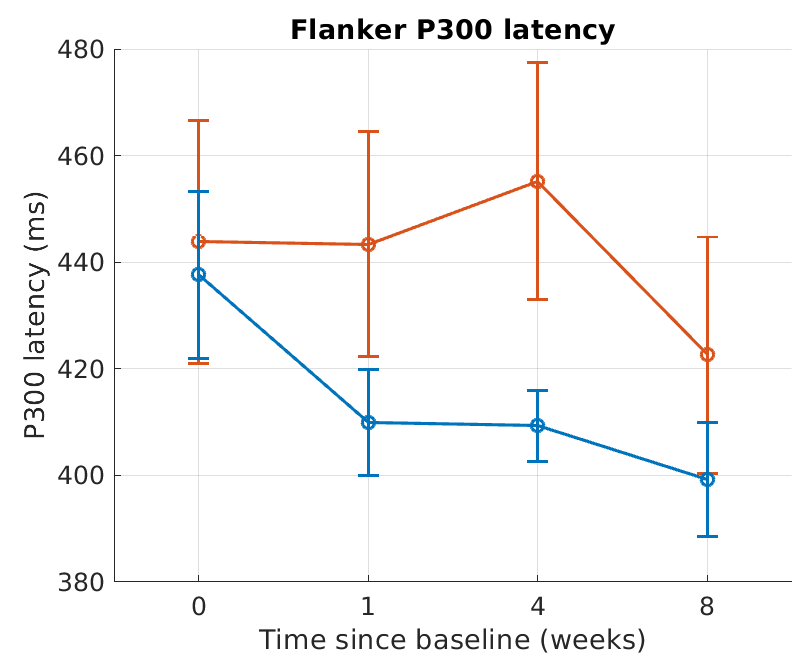

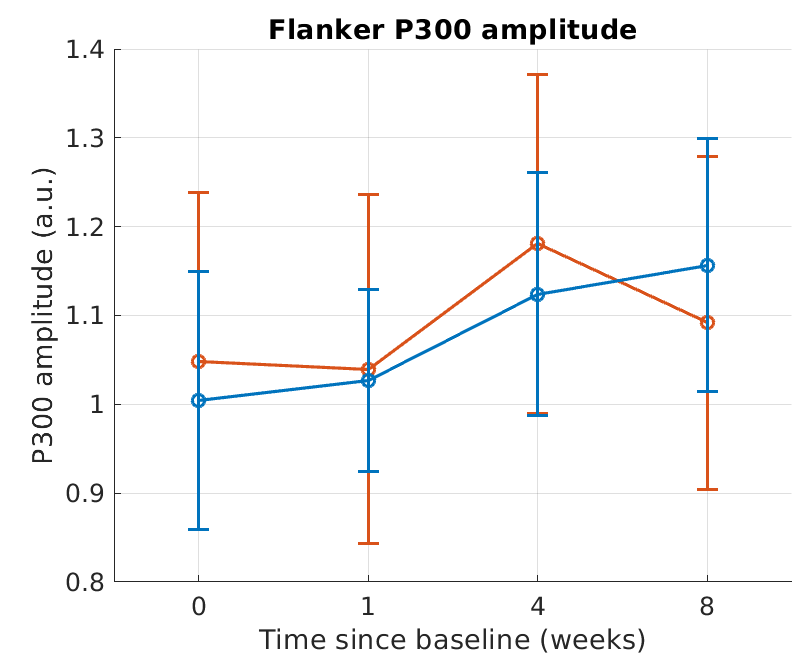

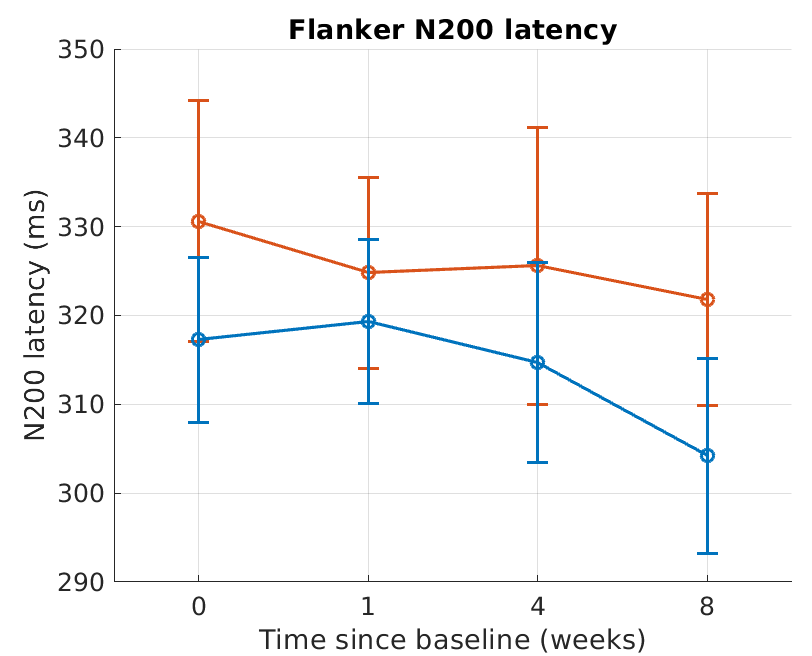

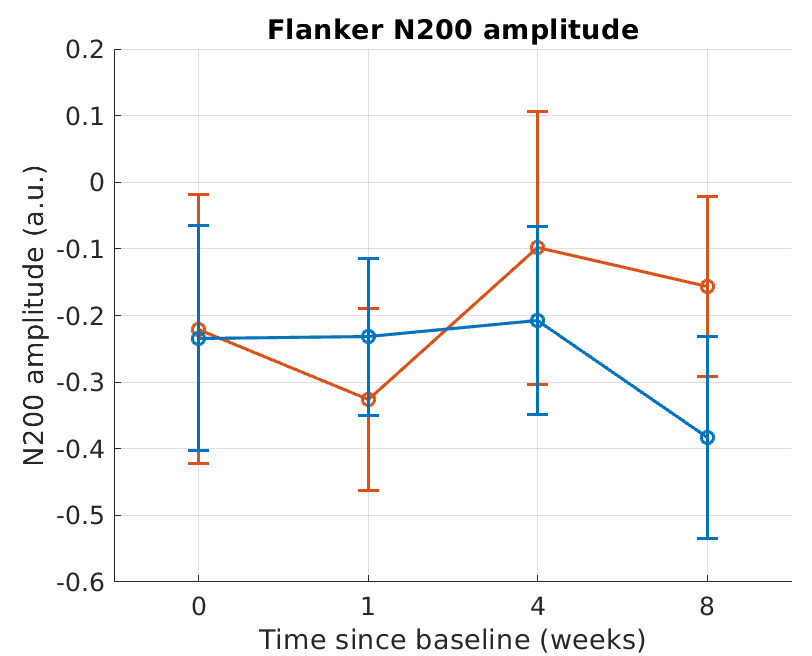

Active

Sham

MID-FRONTAL CHANNELS (Fz, FCz)

Baseline

Week 4

**Figure S4.** ERP waveforms from mid-frontal EEG channels obtained during incongruent trials of the EFT are shown for each treatment group at baseline and at 4-week follow-up (Top). Shaded regions depict the standard error of the mean. The trajectory of the amplitudes and latencies of both N200 and P300 are shown at baseline and all follow-up timepoints (Bottom). *Treatment* X *Timepoint* interaction was not significant for any of the features. Similar to left hemisphere channels, mid-frontal P300 amplitudes exhibited an increasing trend in both groups during the treatment period.

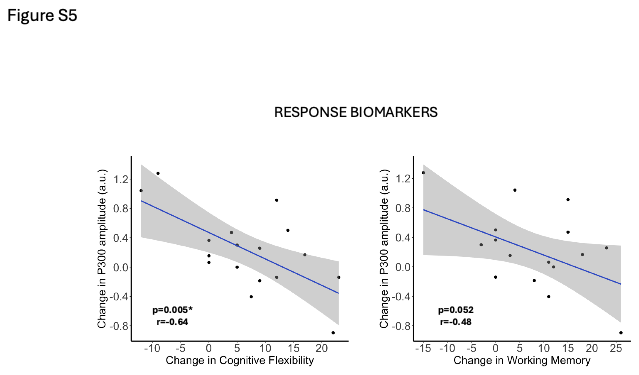

**Figure S5.** The scatterplots demonstrate the relationship between changes in P300 amplitudes from baseline to week 8 and changes in cognitive scores for two domains (cognitive flexibility and working memory) in the same timeframe across participants who completed all follow-up visits. The participants showing less increase (or even decrease) in P300 amplitudes exhibited more improvement in cognitive flexibility.
